# Service availability, readiness, accessibility, and utilisation for neglected tropical diseases of the skin: A cross-sectional evaluation in Atwima Mponua district, Ghana

**DOI:** 10.64898/2026.12.04.26369652

**Authors:** Joseph W.S. Timothy, Jacob Novignon, Solomon Gyabaah, Abigail Agbanyo, Jojo Cobbina, Katherine E. Halliday, Michael Marks, Daniel Okyere, Edmond Ocloo, Michael Ntiamoah Oppong, Catherine Pitt, Hope Simpson, Ruth Dede Tuwor, Stephen L. Walker, Dorothy Yeboah-Manu, Rachel L. Pullan, Richard Odame Phillips, Yaw Ampem Amoako

**Affiliations:** Department of Disease Control, London School of Hygiene & Tropical Medicine, London, United Kingdom; Department of Economics, Kwame Nkrumah University of Science and Technology, Kumasi, Ghana; Kumasi Centre for Collaborative Research in Tropical Medicine, Kwame Nkrumah University of Science and Technology, Kumasi, Ghana; Ghana Health Service, Atwima Mponua District, Nhinahin, Ghana; Department of Clinical Research, London School of Hygiene & Tropical Medicine, London, United Kingdom; Noguchi Memorial Institute for Medical Research, University of Ghana, Accra, Ghana; Department of Global Health and Development, London School of Hygiene & Tropical Medicine, London, United Kingdom; School of Medicine and Dentistry, Kwame Nkrumah University of Science and Technology, Kumasi, Ghana

## Abstract

As part of the World Health Organisation’s 2030 Roadmap for Neglected Tropical Disease (NTDs), countries are encouraged to develop expanded decentralised, integrated programmes for skin NTDs. To support programme planning, we developed and implemented a comprehensive toolkit to assess the availability, readiness, utilisation and accessibility of skin NTD services in Atwima Mponua District, Ghana (July 2021). The toolkit expanded the WHO Service Availability and Readiness (SARA) framework, incorporating modules specific to Buruli ulcer, leprosy and yaws and common skin conditions (including scabies), and benchmarked performance against tuberculosis as a tracer condition. Facility surveillance records were reviewed to assess service utilisation, and geospatial approaches were used to estimate travel time under existing and decentralised service scenarios. Skin NTD services were found to be highly centralised, with low readiness scores outside the district hospital and a marked absence of diagnostic services at smaller primary care facilities. Only 26% of the district population currently resides within 2 hours’ walking distance of a facility providing skin NTD services; decentralisation to all primary care facilities could increase this to 84%. These findings reveal substantial gaps in skin NTD service delivery and underscore the potential population benefits of decentralised care models. The developed toolkit provides a scalable approach to evaluating skin NTD service readiness and can guide the integration of skin NTDs into broader health system assessments.

## Introduction

Skin neglected tropical diseases (skin NTDs) are a subgroup of the 20 NTDs recognised by the World Health Organisation (WHO). Their greatest impact is borne by populations living in rural and underserved areas, where access to already restricted health system resources is constrained (1). In line with the WHO 2030 Roadmap, a new strategy promotes the integration of skin NTD control into comprehensive care delivery models (2). The rationale for integration is based on shared elements across care pathways – such as recognition, confirmatory diagnosis and case management – that can be delivered effectively at primary care level. Decentralisation is therefore a key pillar of the 2030 strategy. However, in most endemic countries, skin NTD programmes remain in transition, with service delivery still largely vertical and disease-specific. Consequently, there is limited evidence on the readiness of primary care facilities to provide integrated skin NTDs care.

As health ministries look to integrate and monitor skin NTD services within primary healthcare, standardised tools are required that enable robust evaluation of service delivery. For general health systems assessments, the WHO Service Availability and Readiness Assessment (SARA) tool is widely used in low and middle-income countries to evaluate general health system capacity (3, 4). SARA assessments evaluate whether facilities provide essential services (“availability”) and whether they possess the resources needed to deliver them (“readiness”). Disease-specific evaluation modules have since been developed for conditions including tuberculosis (5) hypertension (6, 7) and cervical cancer (8). A stand-alone lymphatic filariasis (LF) morbidity management readiness assessment, known as the Direct Inspection Protocol or DIP (9), has recently been implemented in Ghana and Vietnam in support of elimination dossiers (10, 11), but no equivalent tool exists for other skin NTDs.

Recent advances in geographic information systems (GIS) have created new opportunities to assess health service equity and accessibility (12). For example, WHO’s Accessmod software enables users to model travel times, referral pathways, and decentralisation scenarios for public health services (13). This approach has been used assess access to a range of health services and emergency response capacity (14–16), but to our knowledge have not yet been applies to skin NTDs or incorporated into SARA-based assessments.

In this study, we present the findings of a comprehensive evaluation for skin NTD services in Ghana, designed as a generalizable model for SARA-based assessments. Ghana is co-endemic for several skin NTDs, including Buruli ulcer (BU), leprosy and yaws (17, 18) and the 2021 Ghana Health Service NTD Masterplan prioritises decentralised and integrated care strategies. In support of this goal, we developed and piloted a skin NTD service evaluation toolkit in Atwima Mponua District, Ashanti Region. The toolkit expands to SARA framework to include modules for BU, leprosy, yaws, and common skin conditions, and integrates facility service data, utilisation records, and GIS-based accessibility analysis to provide a comprehensive assessment of readiness for decentralised skin NTD care.

## Methods

### Study site and background

Atwima Mponua (population 155,250) is the westernmost district of Ashanti Region, 45km from the regional capital, Kumasi. The population is predominantly rural and engaged in small-scale agriculture; the main language spoken is Asante Twi. The district has 16 government-run health facilities: a district hospital in the district capital Nyinahin, 9 health centres, and 6 Community-based Health Planning and Services (CHPS) facilities (Figure 1). In Ghana, district hospitals and health centres are responsible for providing primary clinical care services, whereas CHPS facilities deliver health promotion and prevention activities to communities. No Ghana Health Service (GHS) interventions specifically targeting skin disease have been conducted in Atwima Mponua, nor has there been previous investment in skin NTDs by non-government organisations, private donors or other development partners.

**Figure 1:**
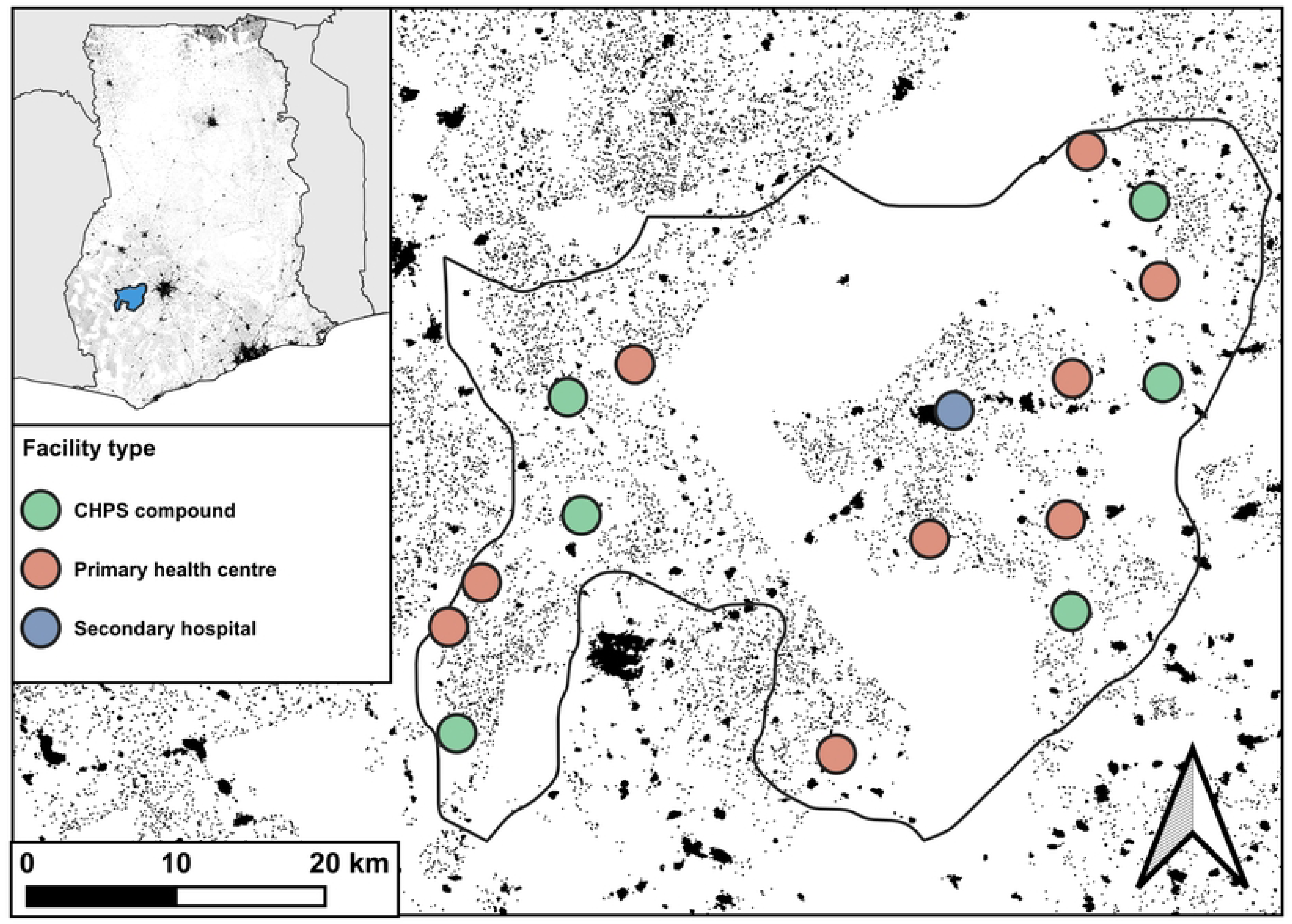
Map of government health facility sites in Atwima Mponua district. Figure also shows human population settlements extracted from GRID3 settle extent estimates (black shaded areas).

### Development of a skin NTD SARA tool

As there are no standardised skin NTD SARA modules within existing WHO protocols, we developed service-specific readiness assessment modules for Buruli ulcer, leprosy, yaws, and common skin diseases. Common skin diseases included scabies, impetigo, and superficial fungal infections (*Tinea capitis* and *tinea corporis*). We also assessed tuberculosis as a tracer condition because of its similarities in diagnostic and case management pathways to many skin NTDs (laboratory confirmation, anti-microbial therapy with staged follow-up, active case-finding). For each condition, we defined a consistent set of 8 domains (listed in Table 1), with nested ‘tracer indicators’ across all outcome conditions. Each domain and its associated tracer indicators (Supplementary Information 1) were refined through a series of consultations with dermatologists, disease-specific experts, and GHS staff (YAA, ROP, DYM, RLP, SW, MM, JC). The maximum score for each domain was defined as the gold standard of care expected under GHS guidelines. The draft tool was piloted in 2 facilities in a nearby district, and modified prior to conducting the evaluation in Atwima Mponua.

**Table 1:**
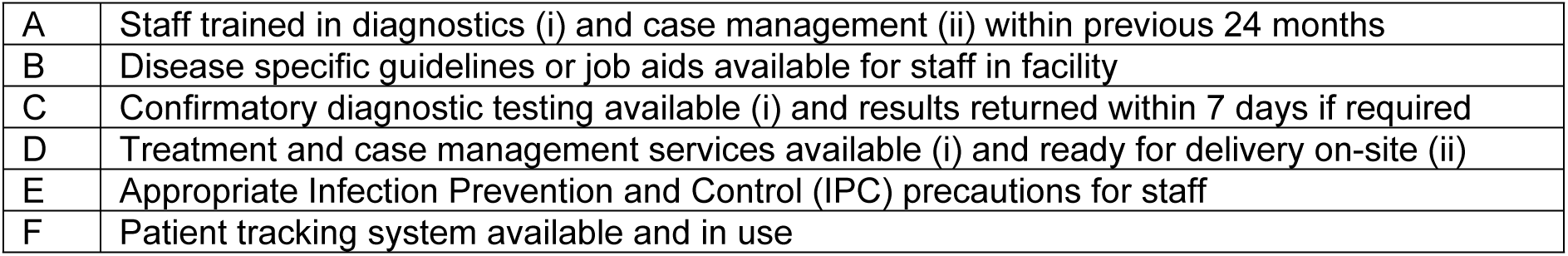
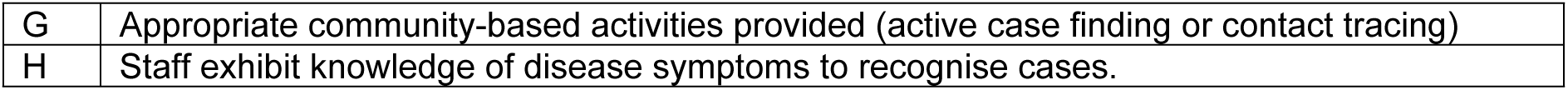
Domains used to assess service availability and readiness for skin NTDs (BU, leprosy and yaws) and tracer condition (TB).

|  |  |
|---|---|
| A | Staff trained in diagnostics (i) and case management (ii) within previous 24 months |
| B | Disease specific guidelines or job aids available for staff in facility |
| C | Confirmatory diagnostic testing available (i) and results returned within 7 days if required |
| D | Treatment and case management services available (i) and ready for delivery on-site (ii) |
| E | Appropriate Infection Prevention and Control (IPC) precautions for staff |
| F | Patient tracking system available and in use |
| G | Appropriate community-based activities provided (active case finding or contact tracing) |
| H | Staff exhibit knowledge of disease symptoms to recognise cases. |

### Service availability and readiness assessment (general and skin NTD specific)

At all GHS registered health facilities, we conducted the general service availability and readiness assessment (SARA) according to most recent WHO published protocols (3), and implemented our skin NTD service availability and readiness assessment modules. Trained researchers collected data from all 16 government health facilities during a 2-week period in July 2021. They collected written informed consent from the facility lead prior to initiating interviews, which they conducted with the focal persons for each disease area or, if the focal person was unavailable, their delegate. Where appropriate, they asked permission to observe facilities and/or materials for confirmation. If the interviewee reported that no services were available for an outcome condition, the facility was scored a zero for all tracer indicators other than those associated with infection prevention and control and physical infrastructure.

### Review of routine surveillance records

Surveillance records for the outcome conditions were reviewed at all health centres and the district hospital (n = 10) for the 12 months preceding data collection (July 2020 – June 2021) and for the 12 months preceding the 2020 COVID-19 pandemic (January – December 2019). CHPS compounds were not assessed due to the low utilisation of surveillance and reporting systems for skin disease. For each disease, team members interviewed health facility staff responsible for surveillance and reporting to document all mechanisms of recording and reporting skin disease. Team members then reviewed reporting pathways for all case-based forms (i.e. case reporting forms or line lists) and aggregated monthly and annual totals, recording all cases and associated demographics within the two time periods. Last, for each 12-month period, the general outpatient department (GOPD) register was reviewed page by page, with all common skin disease and skin NTD cases documented alongside any associated demographics.

### Data management and analysis

For both the readiness assessment and review of surveillance records, data were collected using electronic tablets running open data kit (ODK), with data encrypted and stored on password-protected servers at the London School of Tropical Medicine and Hygiene, UK.

Service availability and readiness scores were calculated as per the WHO SARA protocol (3), summarising scores by facility and by quality indicator and domains to identify sub-optimally performing facilities as well as common indicators and domains of concern across facilities. To calculate scores, all readiness assessment tracer indicators (including general SARA and skin NTD indicators) were given binary scores based on respondent answers (i.e. “1” if available, or “0” if otherwise). The total scores for each domain were then calculated as the mean score of these binary indicators, and standardised to express as a score out of 100 for that domain. We then calculated the mean of each domain score, and expressed the general and skin-NTD service readiness indices as scores out of 100 for each health facility. Finally, overall mean scores for the district were calculated as a mean of facility averages. The Kruskal-Wallis test was used to formally assess difference in condition-specific domain and composite readiness scores between facility types (excluding the hospital, as a single-membership group). It should be noted however that due to small sample sizes, significance values should not be over interpreted.

To assess utilisation, we quantified the number of skin NTD and common skin disease cases using surveillance records reviewed at each facility. Where there were discrepancies between recording types, the greater case load was used. We also calculated each disease burden as a proportion of total outpatient service utilisation. Total consultations in the annual outpatient register were used as the denominator for the service utilization indices.

Using the results of our service readiness evaluation, we evaluated the accessibility of health services in Atwima Mponua using geospatial analysis. We estimated the travel time to health facilities – motorized transportation and by foot – for the entire population of Atwima Mponua. Travel time was estimated using 1x1km friction surfaces developed by the Malaria Atlas Project (19) and GPS coordinates for all 16 GHS facilities. We generated accumulated cost surfaces for Atwima Mponua in R using the raster (version 3.6-14) and gdistance (version 1.6.2) packages at 1x1km resolution for each of three possible future scenarios reflecting different degrees of decentralisation: i) hospital-based service only, ii) hospital and health centre-based service delivery, iii) hospital, health centre and CHPS-based service delivery. Each cost surface was classified to two binary indicators: i) duration more or less than 2 hours walking and ii) duration more or less than 30 minutes using a motorised vehicle. We separately stacked each cost surface scenario on to WorldPop 2020 unconstrained UN-adjusted estimates at 1x1km resolution and multiplied the layers to produce pixel-level population estimates for each pre-defined threshold. For each threshold, we calculated the sum of the population living within each pixel.

### Ethics

This project was conducted as part of the Skin Health Africa Research Programme (SHARP) which is a collaboration between the London School of Hygiene & Tropical Medicine (UK), the Kumasi Centre for Collaborative Research into Tropical Medicine and the Noguchi Memorial Institute of Medical Research (both in Ghana), the Armauer Hansen Research Institute and Addis Ababa University (both in Ethiopia). Ethical approval for the formative research and development of the intervention described in this article was obtained from the Noguchi Memorial Institute for Medical Research (NMIMR), Ghana (022/20-21) and the London School of Hygiene and Tropical Medicine, UK (LSHTM Ethics Refs: 22604, 28445). Approval for implementation and evaluation of the proposed intervention has also been obtained from the Ghana Health Services Ethics Committee (GHS-ERC 010/03/23) and the Committee of Human Research, Publication and Ethics (CHRPE), Kwame Nkrumah University of Science & Technology, Kumasi (CHRPE/AP/153/23). All participants provided written informed consent.

## Results

### General service availability and readiness assessment in Atwima Mponua district

Using standardised, normalised WHO indicators, the composite general service availability index (an overall composite score of the unweighted averages of the three indices: health infrastructure, health workforce and service utilization) was 50.6 (Figure 2A). This means that approximately half the indicator criteria were not met across all facilities in the district. The availability of clinically trained health workers was the strongest resource identified (77.9) with health infrastructure (51.3) and service utilization by the district’s catchment population markedly lower (45.1). Among subsidiary service availability indicators (Figure 2B), both inpatient bed density (25.0) and outpatient service utilization (10.9) were identified as areas considerably lower than recommended standards.

**Figure 2:**
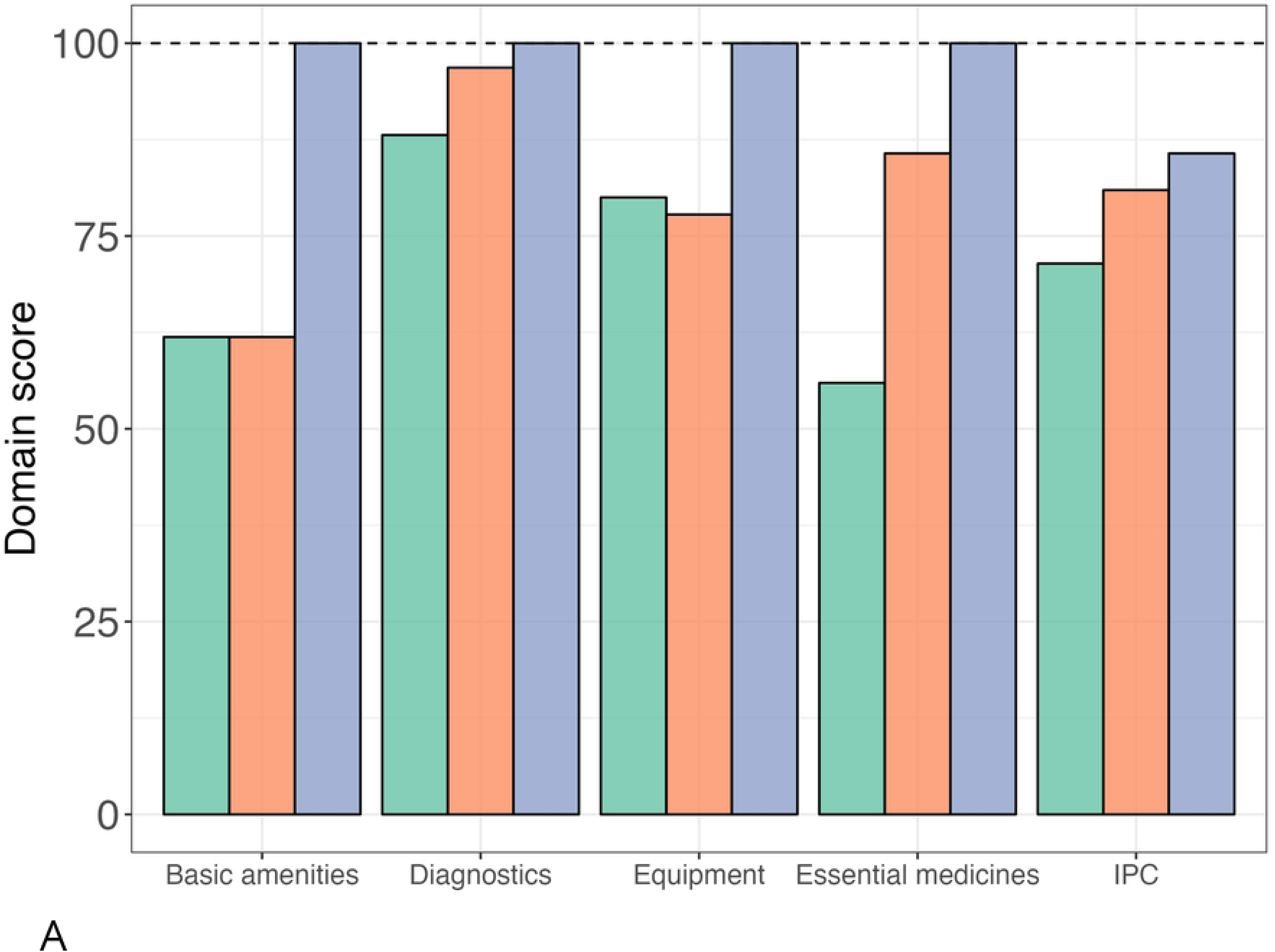
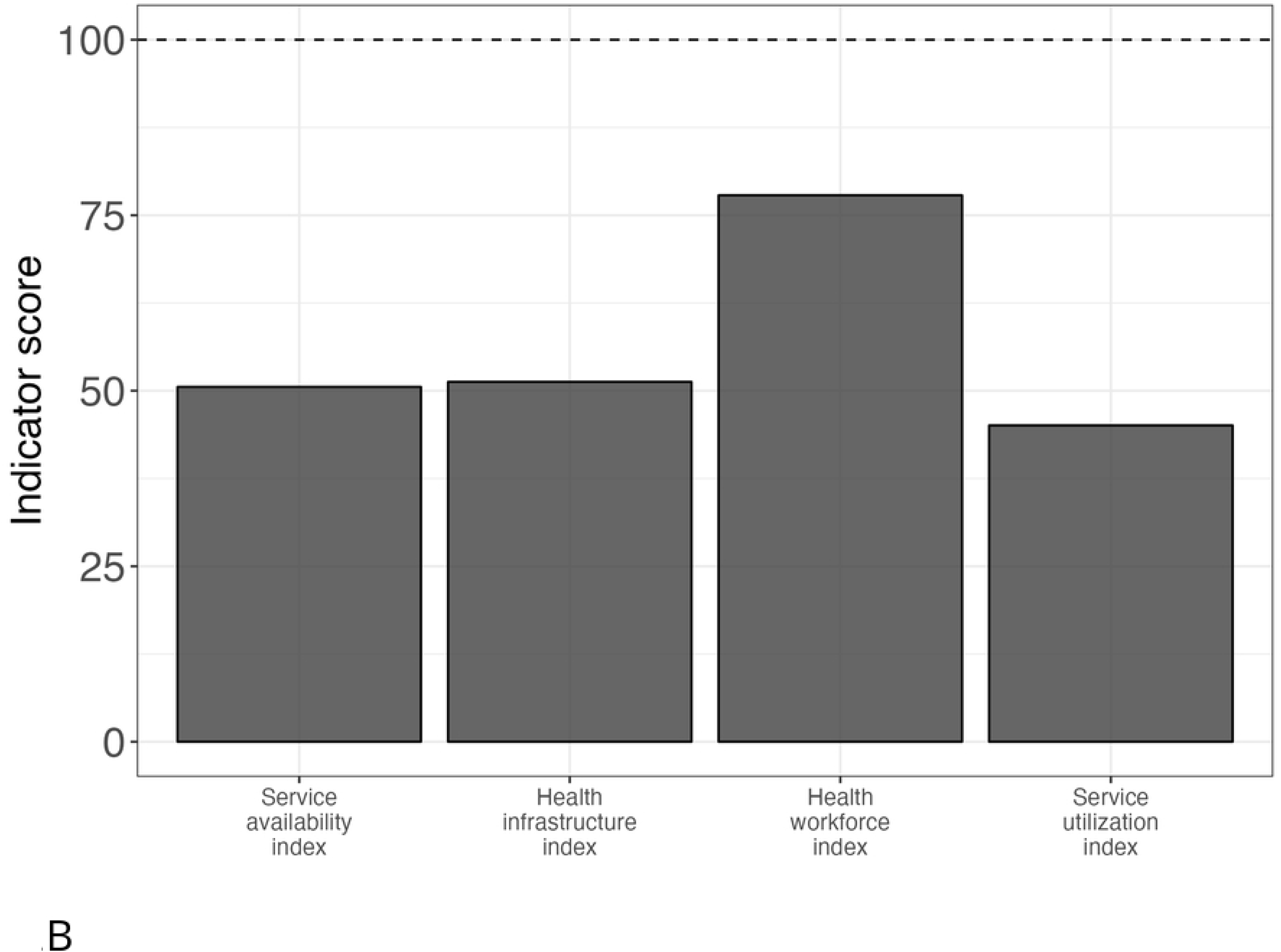
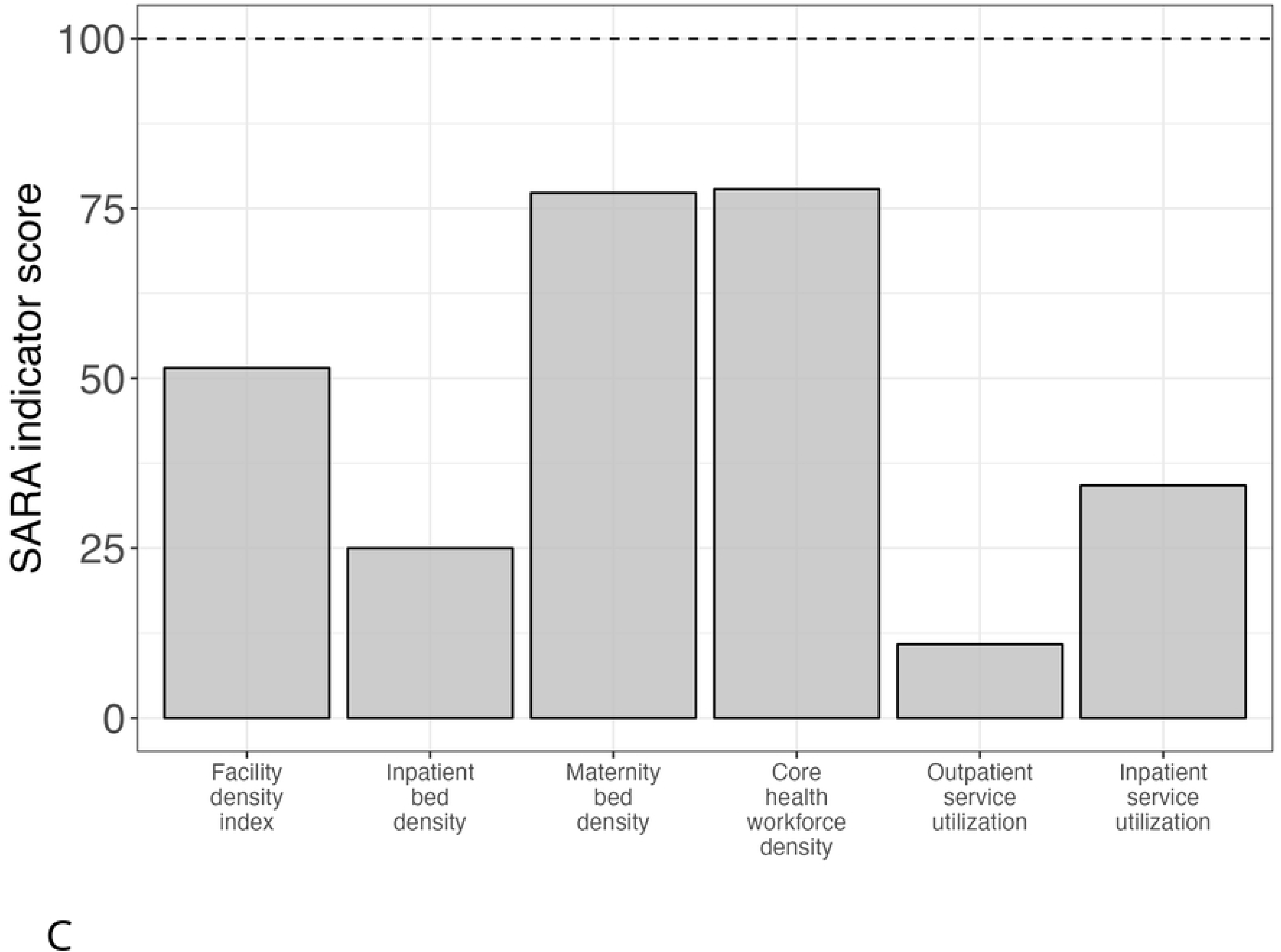
General service availability indicators (A-B) and readiness domain scores (C) for all government run healthcare services in Atwima Mponua district. Panel C shows mean service readiness domain scores across hospital (blue), health centres (red) and CHPS compounds (green). Dashed lines at show maximum possible scores according to WHO recommended service provision. IPC: Infection Prevention & Control

Overall service readiness (an overall composite score comprising of basic amenities, diagnostics, equipment, essential medicines and infection prevention and control) across all district facilities was 83.1, i.e. approximately 17% below WHO recommendations. Readiness scores were highest (97.1) at the district hospital, lower (80.6) for health centres, and lowest (71.5) for community based CHPS compounds. The breakdown of the domains constituting these overall service readiness scores are presented in figure 2C. Our findings demonstrate that whilst the district hospital scores highly and exhibits maximum readiness across four of five domains, health centres and CHPS compounds both lack some basic amenities, essential medicines, infection prevention and control (IPC) measures and specific equipment with lowest scores typically observed in CHPS compounds. In the basic amenities and equipment domains, CHPS compounds scored the same or better than health centres respectively. These data also highlight the high general diagnostic service domains scores across all levels of the health system.

### Skin NTD and common skin disease SARA evaluation

Overall skin NTD service availability and readiness scores varied across diseases and facility type and were markedly lower compared with the general readiness index (Figure 3A). Scores were consistently higher for the hospital across all conditions, with a notable difference observed between the hospital and health centres. Only the hospital and one health centre reported offering diagnosis, treatment and management of all three skin NTDs considered in this assessment. Leprosy services were especially fragmented and largely absent outside of the two facilities that offered skin NTD services across all conditions. Five facilities stated that they provided no services at all for leprosy, two for BU, four for yaws and three for common skin diseases.

**Figure 3:**
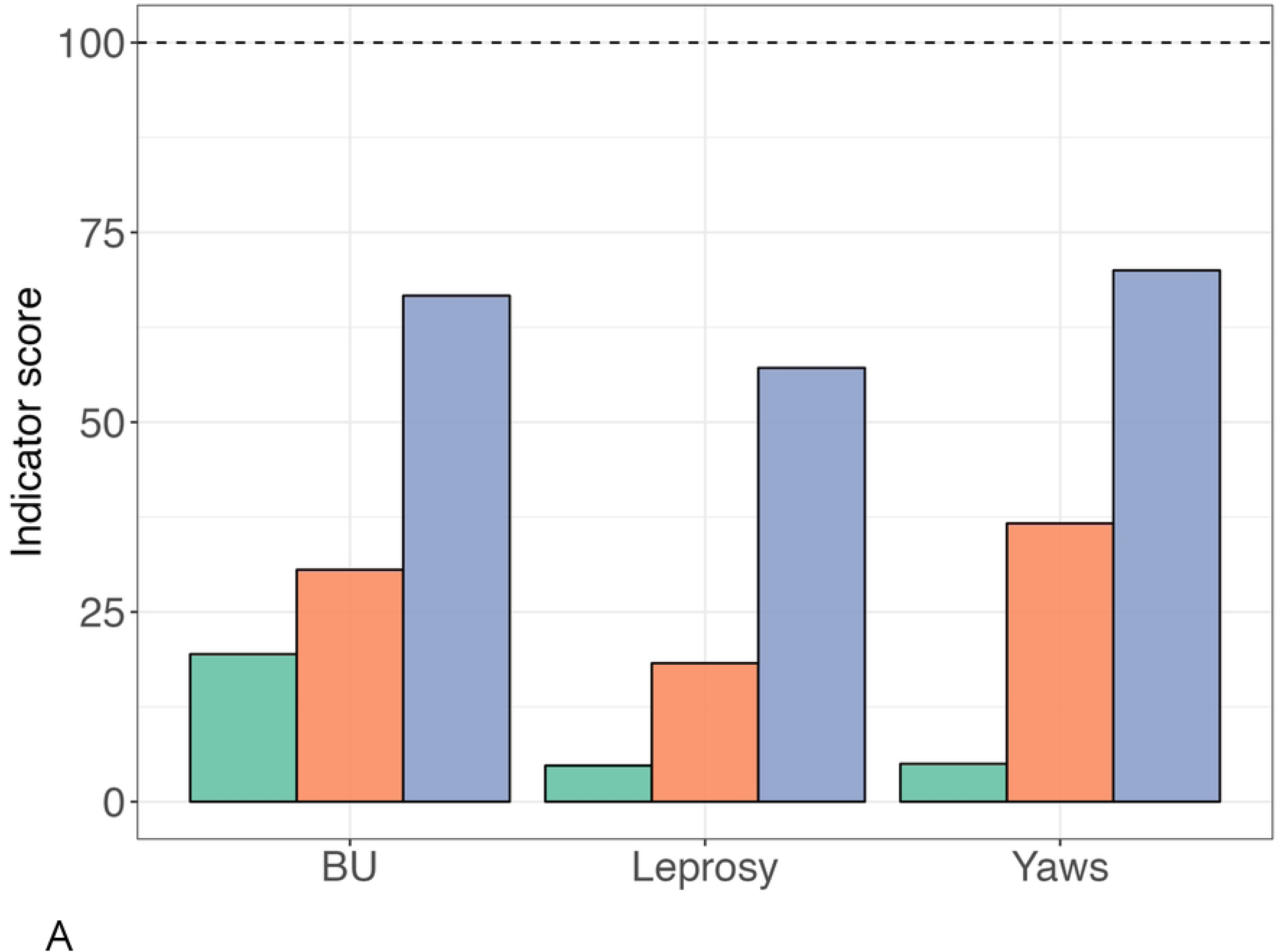
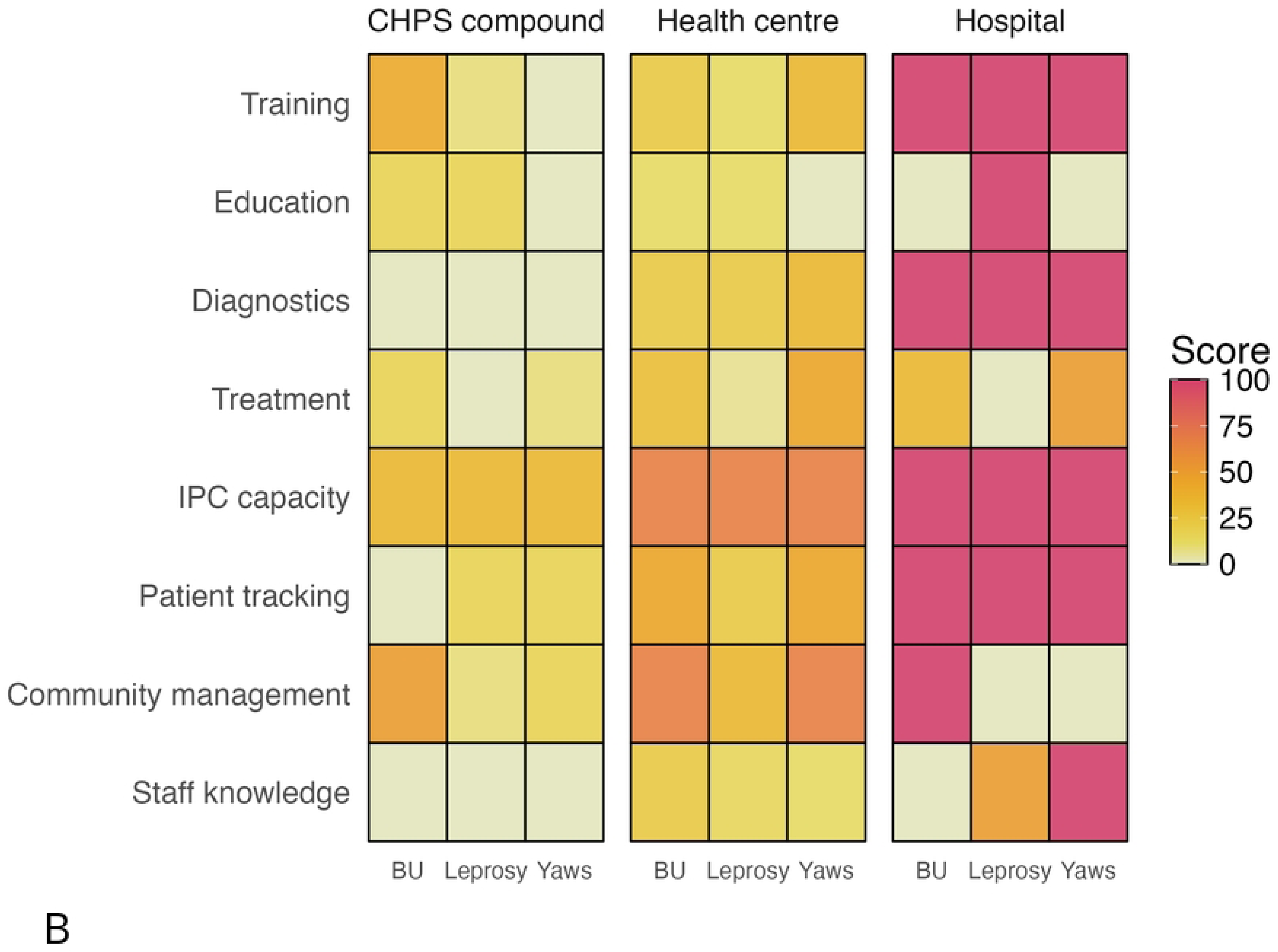
SARA index (A) domain (B) scores for skin NTDs evaluated. In (A) bars indicate mean score for hospital (blue), health centres (red) and CHPS compound (green). In (B) x-axis labels are SARA domains and colours represent the mean score of all facilities of the same type (CHPS, health centre or hospital) within each domain

**Figure 4:**
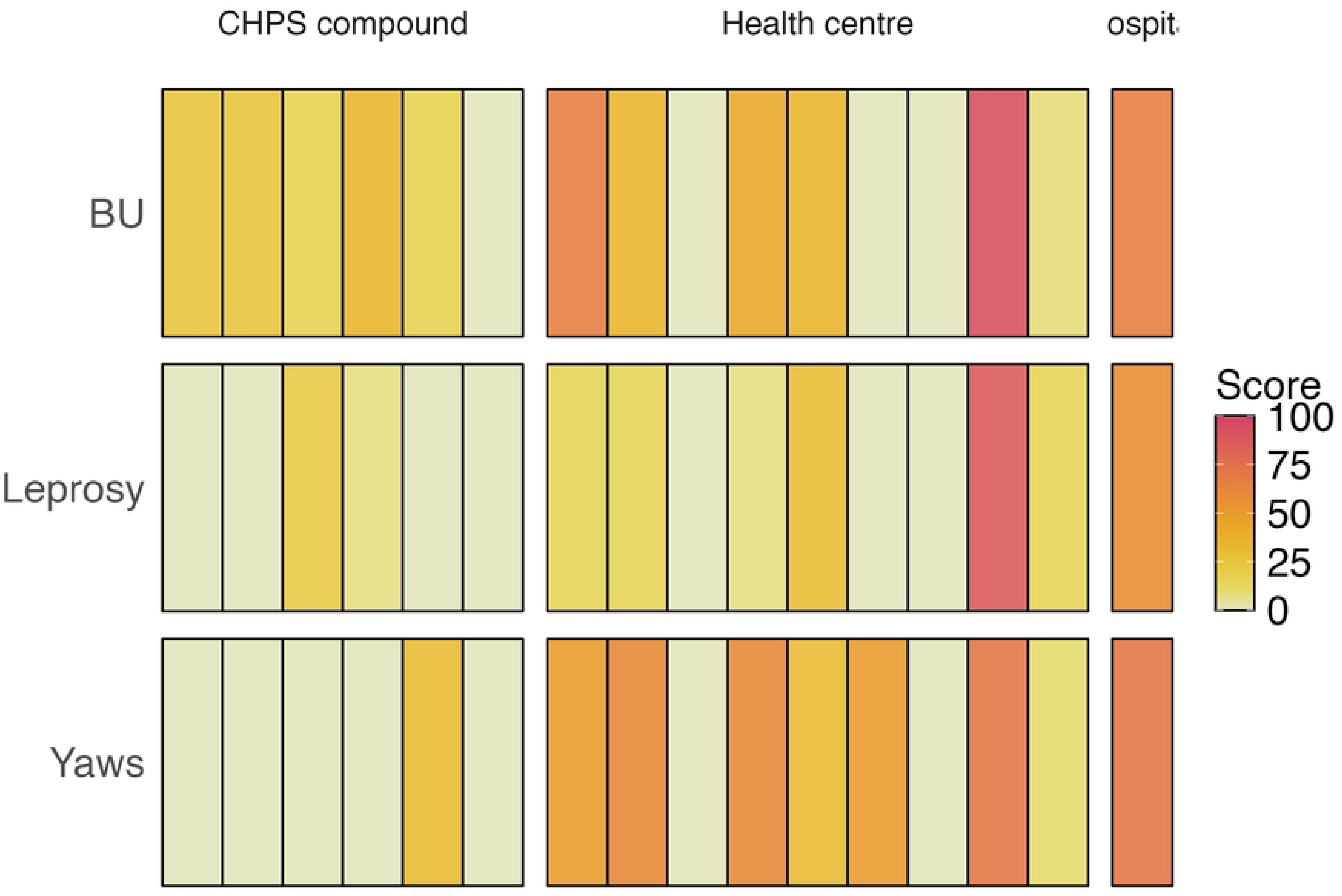
Skin NTD readiness index scores at individual facility level. Each facility is represented by a column on the x-axis.

Across all skin NTDs, overall readiness scores were lowest at CHPS level, with notably limited service delivery for all diseases (<20; i.e. fewer than 20% of tracer indicators were present) though this was particularly marked for leprosy (9.4) and yaws (7.3). Health centres scored consistently above CHPS compounds (average score across centres: BU 32.4, Leprosy 20.1, Yaws 36.1), although this difference was only of statistical significance for yaws (*p*=0.05). Patterns of delivery were often inconsistent, with variation in readiness scores both within individual health facilities (which reported offering services for some conditions but not others) and between facilities of the same type. For example, individual health centre readiness scores for BU ranged between 0 and 68.8, whilst the highest scoring health centre for yaws readiness (62.5) had a leprosy readiness score of only 12.5.

Scores also varied across assessment domains for each skin NTD (Figure 3B, Supplementary Information tables S1-S3). The availability of diagnostic services was particularly low, with a maximum of 4/16 facilities offering yaws rapid diagnostic tests and 3/16 offering either clinical confirmation for leprosy or PCR-based confirmation for BU. There were no staff trained in BU in 10/16 facilities, leprosy 13/16 and yaws 12/16. No CHPS compounds reported staff recently trained in leprosy nor yaws. Anti-microbial therapy for BU and yaws was overseen at less than half of district facilities (7/16), with none stocking those antimicrobial agents for BU and only 3 of 16 for yaws. Only a minority of facilities provided wound dressing services for BU (5/16) and only the district hospital reported offering antimicrobial treatment for leprosy, though multi-drug therapy was not kept as stock. Some facilities reported conducting community-based case finding activities (BU 10/16, leprosy 4/16, yaws 7/16); however, leprosy contact-tracing was largely unavailable (3/16). Surveillance capacity was also low, with a minority of facilities possessing active patient tracking and reporting systems (BU 5/16, leprosy 4/16 and yaws 6/16).

Staff had little knowledge of skin NTD symptoms, with staff able to recognise all clinical forms of BU (nodule, oedema, osteomyelitis, plaque, and ulcer) at only 2 facilities. Similarly, very few facilities had staff able to recognise ulcerative and papillomatous presentations of yaws (2/16), and typical forms of paucibacillary leprosy (1/16), multibacillary leprosy (2/16) and disability associated with leprosy (3/16). Few facilities employed clinical staff who had been recently trained in the treatment and management of at least one skin NTD (BU 5/16, leprosy 2/16, yaws 4/16) and fewer possessed guidelines for diagnosis and management (BU 2/16, leprosy 3/16, yaws 0/16).

The overall CSD readiness score ranged between 85.7 for the hospital to an average of 32.9 across CHPS facilities, although there was no strong evidence of a difference in readiness between health centres and CHPS facilities (see Supplementary table S4). Health centres and the district hospital reported that they commonly manage tinea corporis (7/10 facilities), eczema (5/10), scabies (4/10) and impetigo (4/10). In contrast, CHPS compounds reported that they rarely see outpatients with common skin diseases other than tinea corporis (reported at 3/6 CHPS facilities). Just under half of all facilities had staff trained in the diagnosis and management of common skin diseases in the past two years (7/16). Most health facilities maintained supplies of at least one treatment for at least one common skin disease, although no facilities stocked the full list of 7 essential skin medicines included in the survey. The most common treatment available was oral antibiotics (13/16), followed by topical antibiotics (5/16), topical corticosteroids (5/16) and topical antifungals (5/16). Notably, no facilities reported stocking scabicides.

### SARA evaluation of TB as a tracer condition

As shown in Figure 3 and Table S5, TB service readiness scores were consistently higher than those for BU, leprosy and yaws for both health centres and CHPS facilities, and comparable for the district hospital. Overall, more facilities had staff recently trained in TB diagnosis (9/16) and diagnostic tools available (8/16). Despite this greater coverage, half of these facilities still reported delays in receiving results of diagnostic tests (4/8). The number of facilities with staff recently trained in TB case management was the same as BU (5/16) and eight facilities offered treatment, though only three had treatment in stock. More facilities had guidelines for TB diagnosis and management (8/16) than for skin NTDs and we observed greater use of patient tracking systems (9/16). Community-based case finding (7/16), however, was less common than seen in BU and the same as yaws. As for skin NTDs, services and materials were located almost exclusively at health centres and the district hospital, although several additional health centres had higher service readiness scores (indicative of greater coverage and thus improved population access to TB services) when compared to their skin NTD readiness scores.

### Consistency and reliability of skin disease surveillance systems

Few skin NTDs were reported in 2020-21, and they represented a very small fraction of general outpatient visits (Table 2). Suspected yaws cases had the highest reported rates at 1.8 per 10,000 per year (28 cases), though these cases were not serologically confirmed. More than half of recorded outpatient visits each year occurred at the district hospital, and nearly all cases (94.4%) of skin NTDs were recorded there (6 of 7 BU cases, the only leprosy case, and 27 of 28 suspected yaws cases in 2020-21), with just 1 BU case and 1 yaws case reported at a health centre. The 27 yaws cases were reported as part of an outbreak investigation in a single village, and managed by a district disease control officer. Overall, 2.5% of recorded general outpatient visits were attributable to common skin conditions. The reporting of cases of common skin diseases was less centralised with 38.8% reported at the district hospital (700/1803) and all health centres recording cases in outpatient registers. The TB surveillance records demonstrated a larger number of cases than skin NTD cases combined (53 cases; 3.4 per 10,000 per year) although reporting was highly centralised, with recorded cases distributed exclusively between the district hospital (21 cases) and one health centre (32 cases).

**Table 2:**
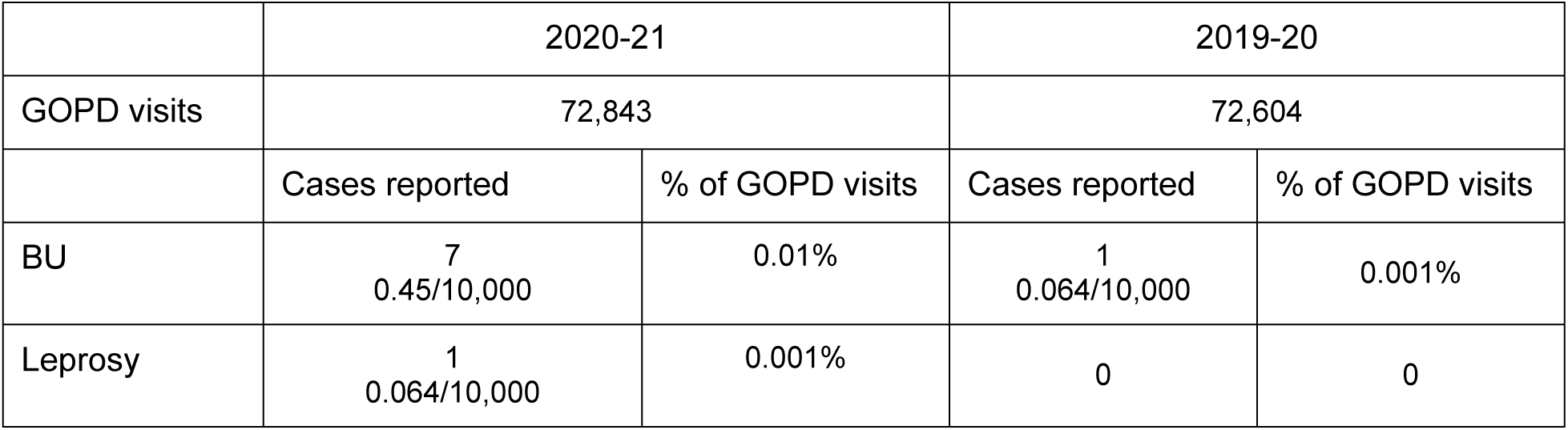
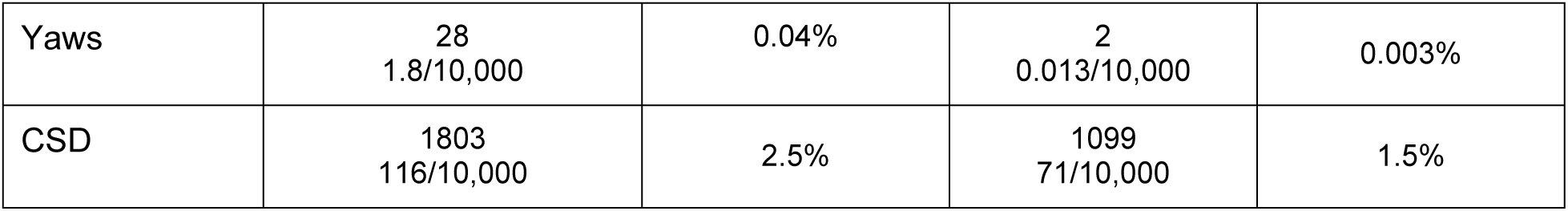
Annual new case detection rate and proportion of general outpatient department (GOPD) visits for skin NTDs and common skin diseases (CSD) in Atwima Mponua for 2020-21 and 2019-20 (pre COVID-19 pandemic).

To account for potential variation in case detection rates due to the COVID-19 pandemic, we compared 2020-21 to 2019 surveillance records. Despite similar total general outpatient visits in each 12-month period, case detection rates for all skin NTDs, common skin diseases, and TB were higher in the period 2020-21 compared to 2019 (table 2).

During the records review process, a variety of methods for documenting new patients were observed for all skin NTDs between health facilities actively participating in surveillance. Recording systems varied from case-based reporting (disease-specific forms or line lists), to total absence of tracking systems, and utilisation of general OPD registers. Inconsistency was also observed in TB recording systems, though common skin disease recording systems were the same across all 10 facilities. Cases of yaws were accurately reported from individual to aggregated reporting levels, though we observed discrepancies in BU and leprosy case numbers despite their low overall case numbers. For common skin diseases, we observed considerable heterogeneity in reliability of reporting. One facility reported all cases exactly as individual records and three facilities aggregated totals within 10% of the individual level figure. Three of the remaining facilities reported total cases within 40% accuracy (n = 3), two were totally incongruent (0 vs 57 cases and 112 vs 700 cases) and one facility lacked any aggregated reporting data for comparison.

### Access to health services under different models of skin NTD service delivery

The geospatial analysis (figures 5 and 6) shows that with a fully centralised, hospital-based model of service delivery, just over half the population (51.4%) lives within 30 minutes travel using motorised transport from services and only one fifth (18.6%) live within 120 minutes by foot (figure 5 and figure 6A). The current service delivery model, in which two facilities (the hospital and one health centre) offer diagnostic, treatment and case management services for the three skin NTDs (figure 6B), provides services to a higher proportion of the population within 30 minutes by motorized travel (38.1%) from services, though only a quarter of the population (25.8%) are within two-hours walking distance from such services. If comprehensive skin NTD services were available at all nine health centres in addition to the hospital, then the population living within 30-motorised and 120-minutes walking travel time would greatly increase to 83.8% and 72.4% respectively. Expanding comprehensive services to include the six CHPS compounds would result in modest further access improvements based on 30 minutes motorised travel time (86.0%), but considerable improvement for those dependent on walking (84.3%).

**Figure 5:**
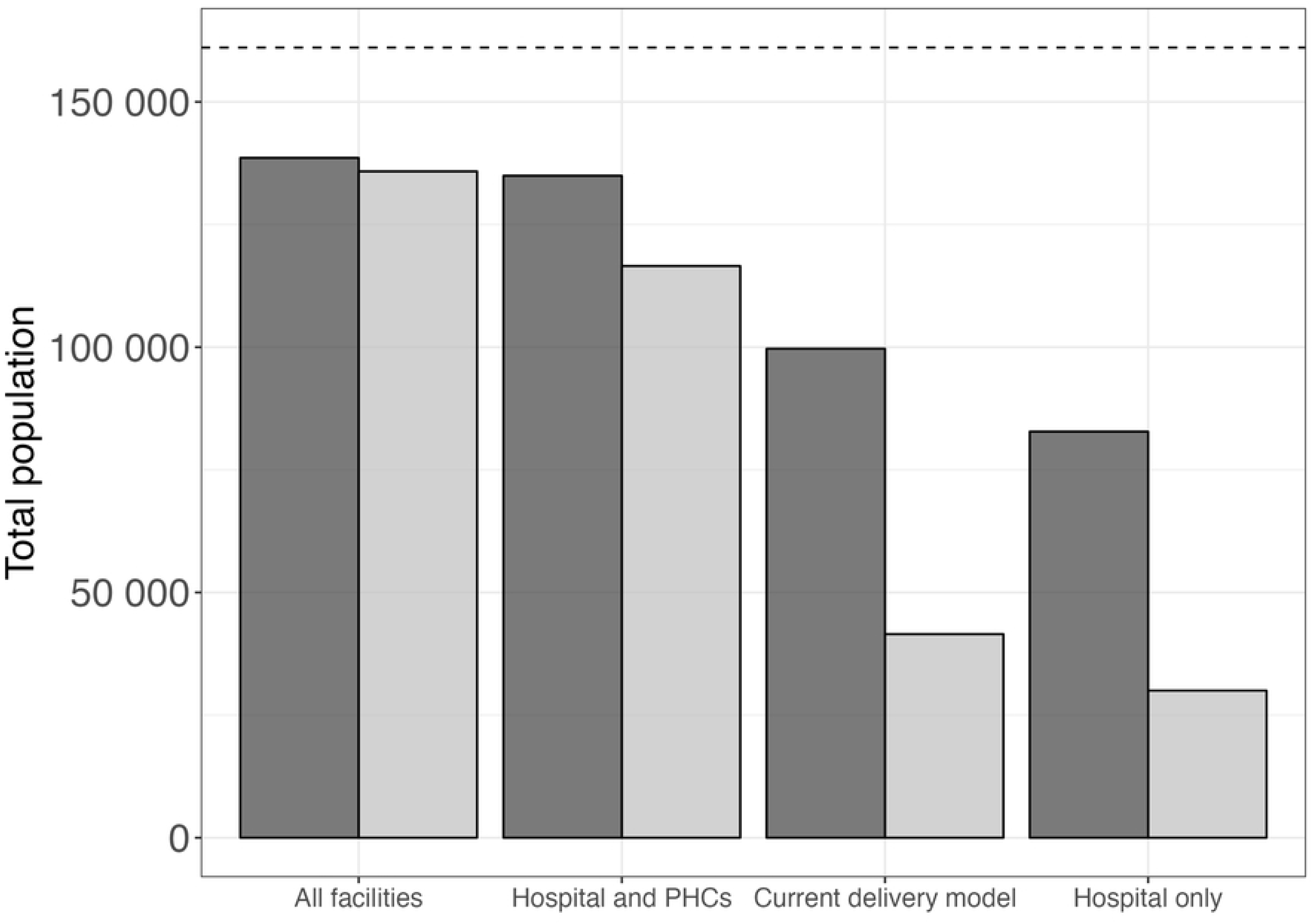
Total population residing within a given travel time to health facilities in Atwima Mponua. Showing the total population over 30 (motorised; green) or 120 minutes (walking; yellow) from service providers across 4 care delivery model scenarios.

**Figure 6:**
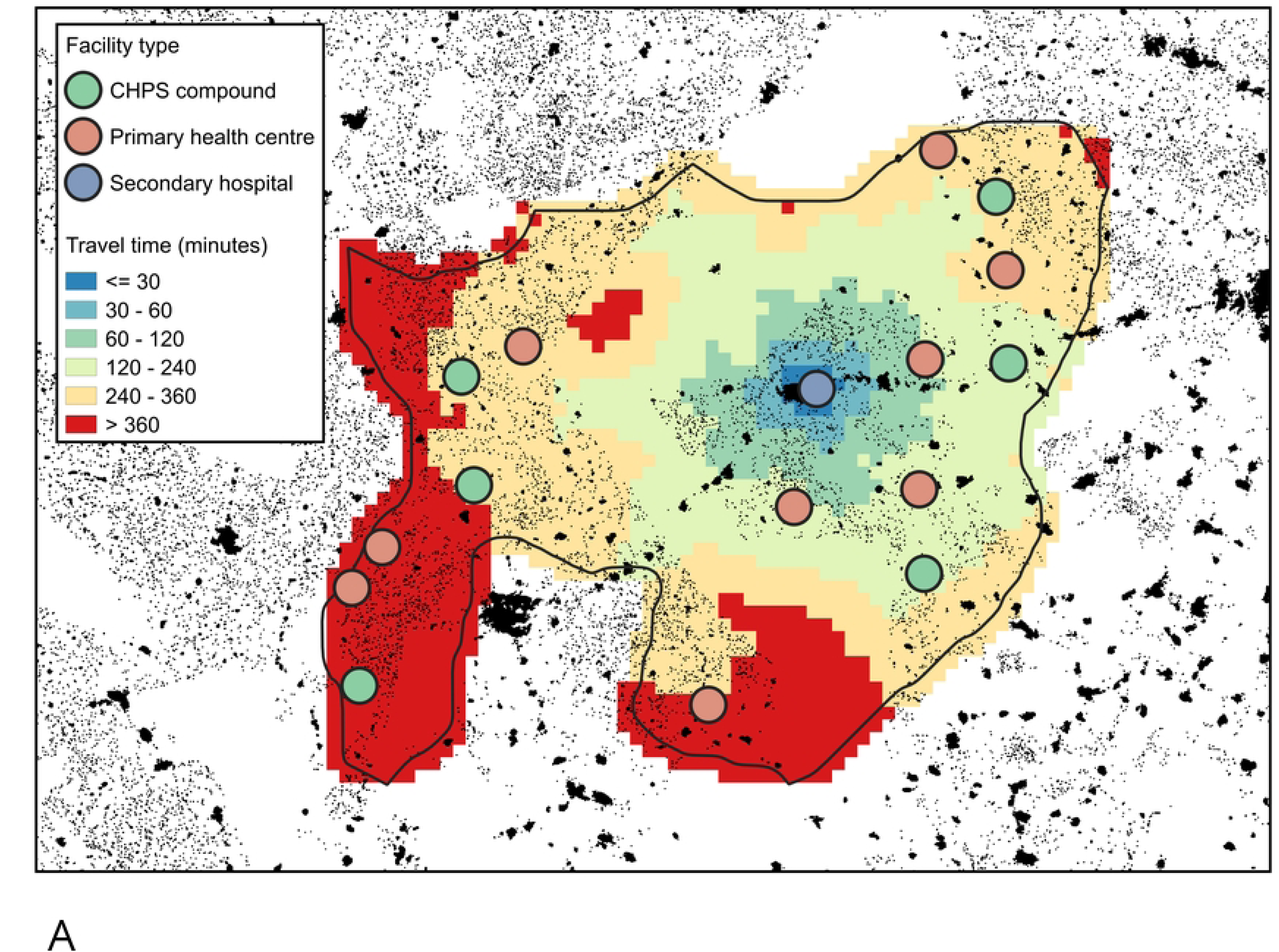
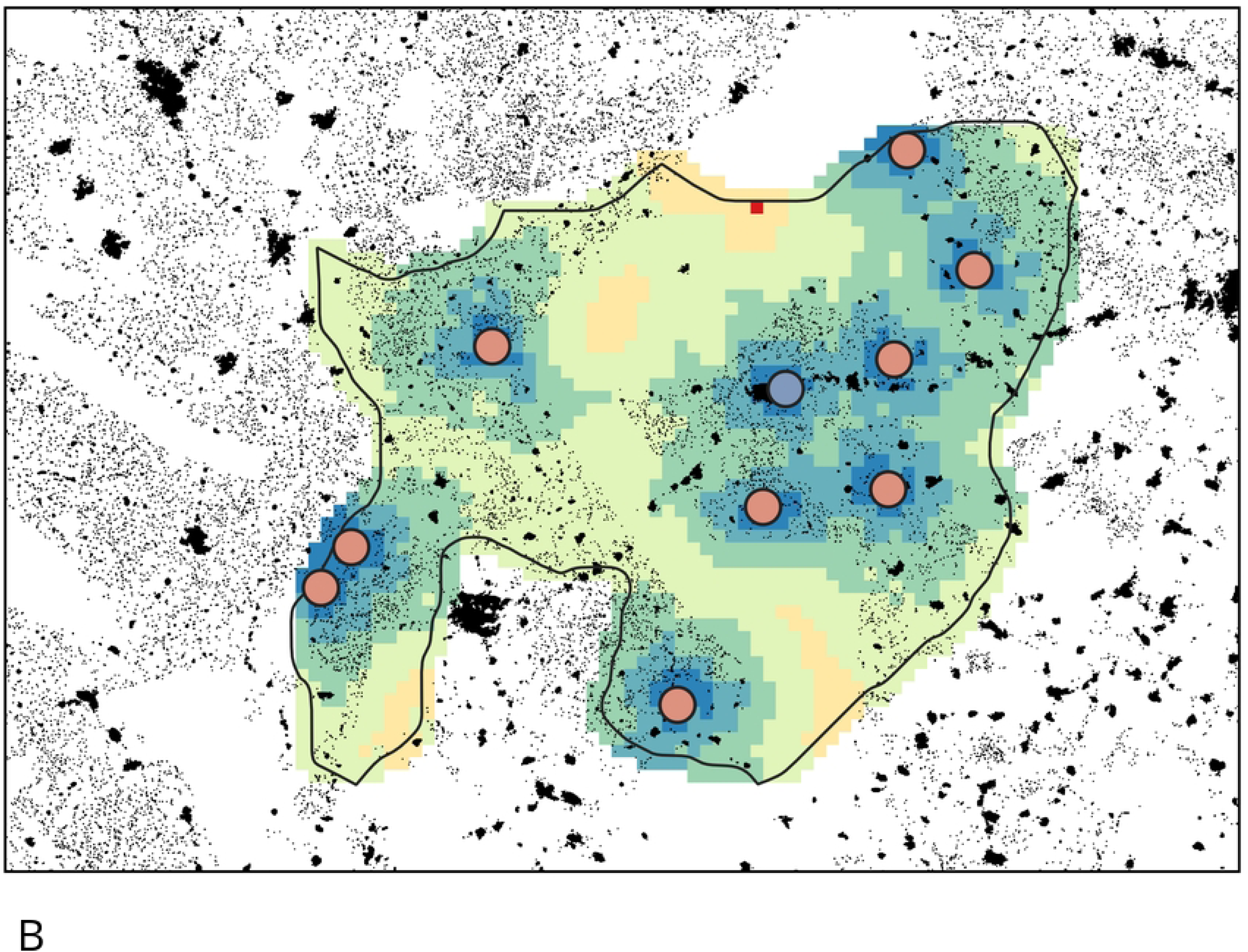
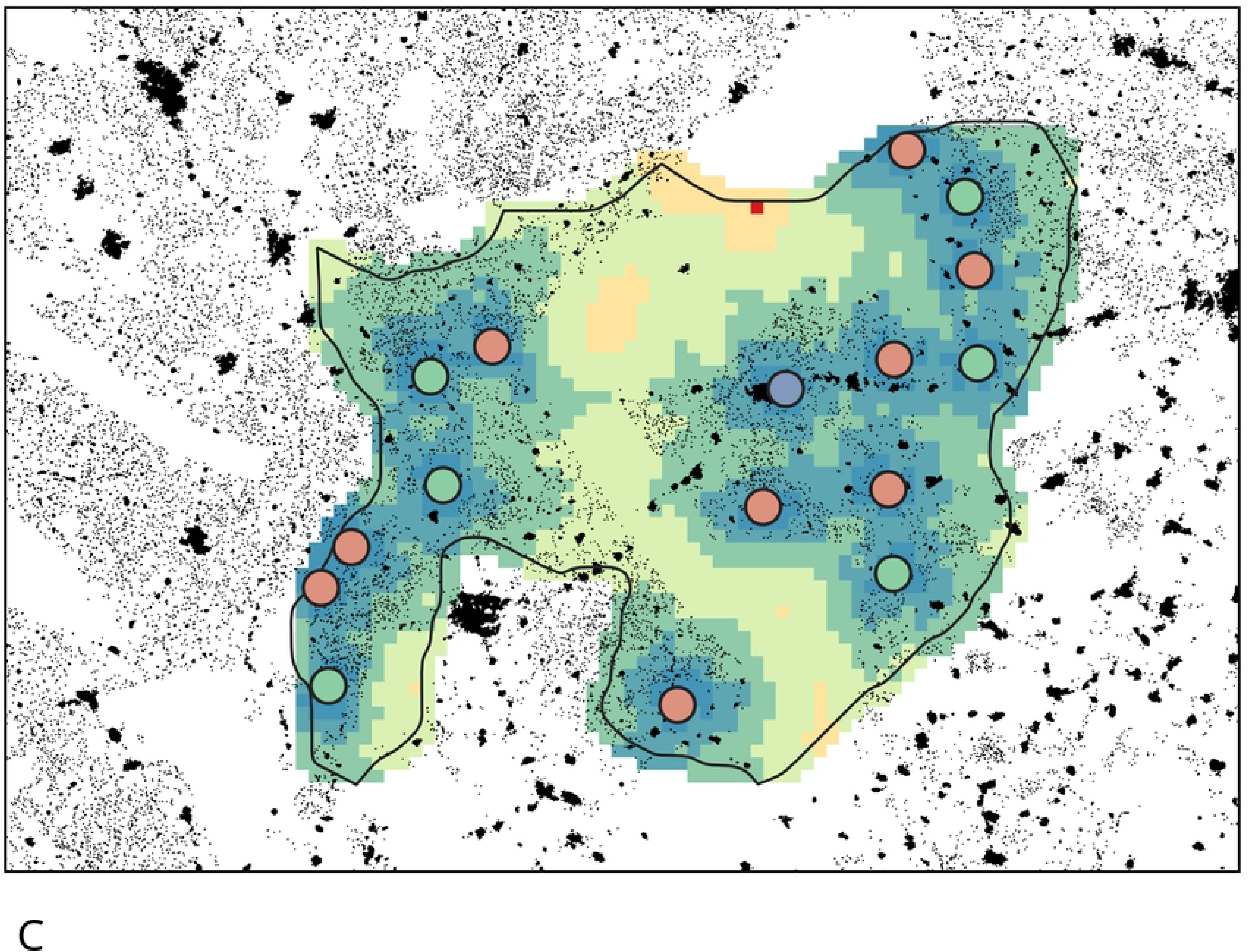
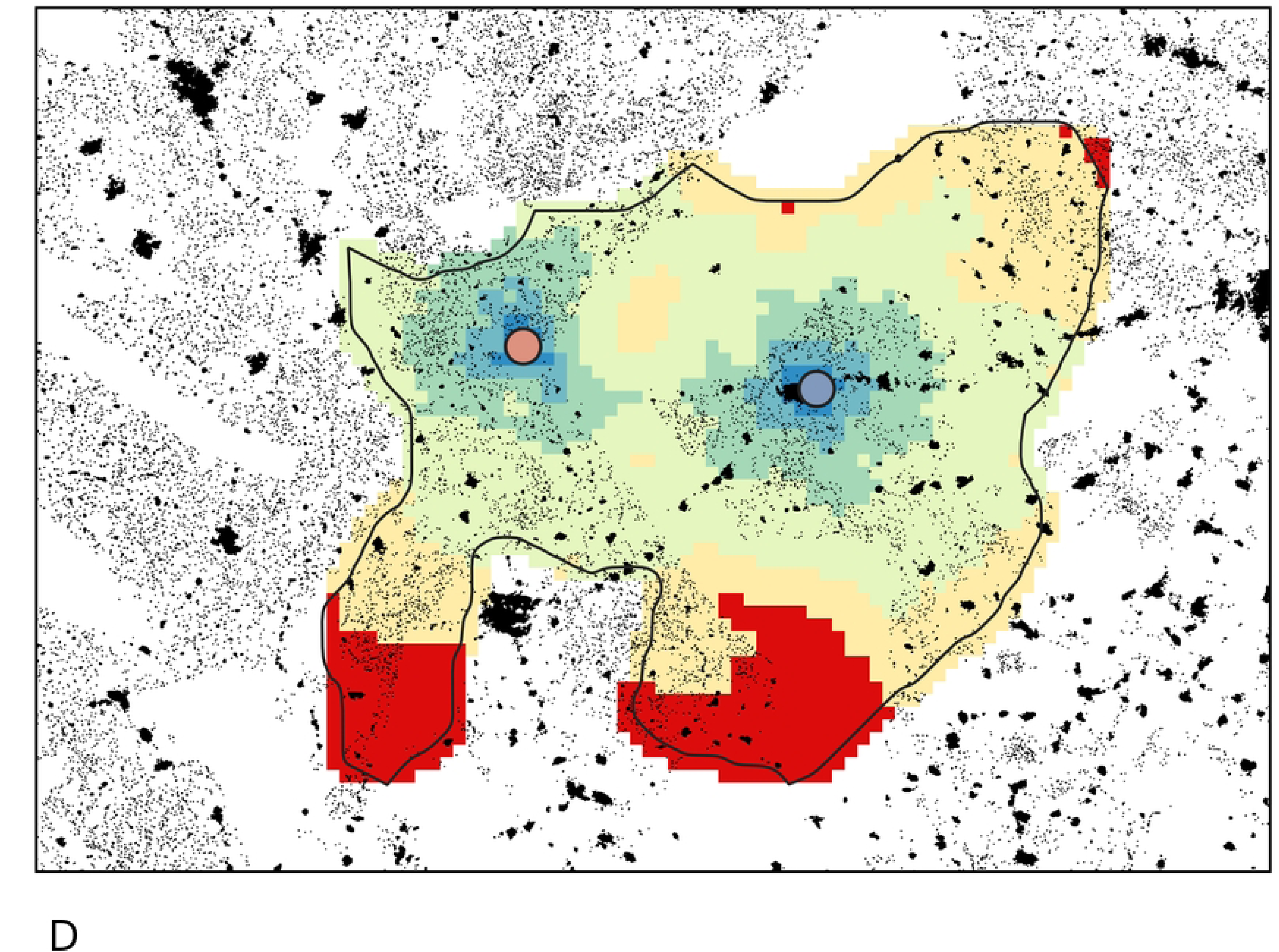
Maps shows estimated walking travel time based on each scenario: the district hospital only (A) the current skin NTD delivery model: district hospital and one other health centre (B) any health centre or hospital (C) or any health facility including CHPS (D). Estimates were made using Malaria Atlas Project friction surface at 1x1km resolution and WorldPop unconstrained gridded population surfaces (UN-adjusted 2020 estimates).

## Discussion

This study provides one of the first comprehensive assessments of service availability, readiness, utilisation, and accessibility for both skin NTDs and common skin diseases within a primary healthcare system. In this district pilot, overall service readiness was comparable to national averages (20), but disease-specific readiness for Buruli ulcer, leprosy and yaws was markedly lower. Diagnostic and treatment capacity for these diseases were largely restricted to the district hospital, with limited staff training and weak reporting at primary care facilities. Most recorded cases were managed at hospital level, and geospatial analysis showed that three-quarters of residents live more than two hours from a facility providing skin NTD services. These results emphasise how disease-specific capacity for skin NTDs remains highly centralised, constraining early detection and equitable access to care. While our data are specific to Atwima Mponua, the district’s health-system profile is typical of many rural areas in Ghana, and the challenges identified - limited diagnostic capacity, weak surveillance, and geographic barriers to access - are likely to resonate across comparable endemic settings.

Our findings are consistent with evidence from low- and middle-income countries showing that improvements in general primary healthcare have often progressed more rapidly than the decentralisation of specialised services. For example, studies from Ghana and elsewhere in sub-Saharan Africa report similar readiness gaps for TB, non-communicable diseases, reproductive health and maternal care, where infrastructure exists but disease-specific expertise and diagnostic tools remain limited (21–26). The shortfall in skin NTD readiness observed here likely reflects this pattern, shaped by the legacy of vertical, externally funded programmes and low domestic prioritisation (27). As seen in leprosy programmes globally, declining case numbers have also contributed to skills erosion and fewer opportunities for refresher training (28, 29). Diagnostic capacity and staff knowledge were particularly weak at CHPS compounds and health centres - facilities intended to serve as the first point of care - highlighting the need for sustained investment in training, supervision, and supply chains (30). Weak surveillance and paper-based reporting systems further hinder case detection and monitoring, as documented elsewhere in Ghana (31–33). In contrast, the stronger TB readiness observed here, and higher lymphatic filariasis readiness reported nationally (10), suggest that decentralised specialist care is feasible. However, the LF service evaluation also noted inadequate medicine and supply availability, and uncertainty amongst health facility staff over whether patients should be managed within general services or by the dedicated LF programme (10).

The inclusion of common skin diseases in this assessment provides important complementary insight. Although readiness for conditions such as eczema, fungal infections, and impetigo was higher than for skin NTDs, major gaps remained in medicine availability and staff training. This is perhaps unsurprising: common skin diseases represent a major but under-recognised public health burden, yet receive limited policy attention and investment globally compared with other health priorities (34, 35). Strengthening their management within primary care offers a practical and cost-effective foundation for integrated skin health, using shared diagnostic and treatment pathways to improve early detection, quality of care, and surveillance for both common and neglected conditions. This approach aligns with WHO’s guidance on integrated, people-centred skin health and the recent World Health Assembly resolution urging Member States to embed skin health within universal health coverage and national health strategies (36).

From a practical standpoint, the skin-NTD SARA tool presented here provides programmes with a rapid yet comprehensive method to generate actionable data on service readiness and availability. Like the WHO Direct Inspection Protocol (DIP) for lymphatic filariasis management (9, 10), it can be implemented alongside the standard SARA tool facilitating logistical alignment and consistency in data collection and analysis (4). When used together, these tools can establish a baseline for service availability, readiness, and decentralisation prior to an intervention and evaluate change over time. Each additional disease module inevitably increases the time required to complete the assessment, and the predominance of paper-based health records in most primary facilities complicates extraction of reporting data. Nevertheless, the toolkit is adaptable to country-specific contexts and can be combined with surveillance record reviews and geospatial accessibility analyses to provide a broader understanding of service utilisation and equity.

Several limitations should be acknowledged. The single-district design restricts generalisability, and the exclusion of private, faith-based, and traditional providers may underestimate service availability, as these actors often play important roles in skin-disease care. Although district borders are defined administratively, people affected by skin NTDs may utilise services in neighbouring districts or these alternative service providers within the district, as has been found for diseases such as yaws and BU (37, 38). Lastly, the cross-sectional design may underestimate temporal variation in service provision. Future studies incorporating multiple districts, mixed-methods approaches, and triangulation with community-level data could provide a more complete understanding of the pathways linking readiness, access, and health outcomes.

Strengthening primary care capacity for common skin diseases offers a logical and cost-effective entry point for integrated skin health, with potential benefits for patient care, surveillance and resources. Our findings emphasise that decentralisation cannot rely solely on reallocating services to lower levels of the health system but must be accompanied by targeted investments in diagnostics, training, and supervision. Building on this evidence, the present assessment informed the design of a pilot integrated and decentralised skin health strategy now implemented across the district (39, 40). More broadly, the skin NTD SARA toolkit provides health ministries with a practical mechanism for evaluating integrated service delivery and generating empirical evidence to guide planning, prioritisation, and monitoring. Embedding such assessments within national health information systems would enable countries to track progress toward WHO 2030 Roadmap targets and ensure that the benefits of health-system strengthening extend to populations most affected by NTDs.

## Data Availability

All data are contained within the paper

## Funding

This work was funded by the National Institute for Health and Care Research (NIHR200125). The funders had no role in study design, data collection and analysis, decision to publish, or preparation of the manuscript.

## Author Summary

To support the WHO 2030 Neglected Tropical Disease (NTD) Roadmap goal of decentralised, integrated programmes for skin NTDs, we developed a comprehensive toolkit to evaluate service availability, readiness, utilisation, and accessibility of skin NTD services in Atwima Mponua District, Ghana. The toolkit covers Buruli ulcer, leprosy, yaws, scabies, and other common skin conditions, and can be integrated with the WHO Service Availability and Readiness Assessment (SARA) framework. Our assessment revealed that skin NTD services are highly centralised, with low readiness scores and limited diagnostic capacity at primary care facilities – particularly for leprosy. Service utilisation also mirrored this centralisation, highlighting major access barriers for affected communities. These findings suggest that decentralization is a key strategy to improve access to and use of skin NTD services but will require substantial investment in training, infrastructure, and diagnostics. The toolkit offers a practical and scalable method to identify gaps in skin NTD service delivery and can be readily adapted for use in other endemic settings.

## Supplementary Tables

**Table S.1.** Domains, Indicators and scores for Buruli Ulcer.

| **Domain** | **Indicator** | **Description** | **Hospital<br>(N=1)** | **Health centre<br>(N=9)** | **CHPS<br>(N=6)** | ***P value \**** |
|---|---|---|---|---|---|---|
| **A. Training** | A1. Trained staff: Diagnosis | At least one clinical health facility staff member trained in diagnosis in the last two years | 1 | 2 | 3 |  |
|  | A2. Trained staff: Treatment and Management | At least one clinical health facility staff member trained in treatment and management in the last two years | 1 | 2 | 2 |  |
|  | ***Average domain score (out of 100) by facility type:*** |  | ***100*** | ***22.2*** | ***27.8*** | ***0.22*** |
| **B. Education** | B1. Diagnosis, treatment and management guidelines | At least one guideline covering diagnosis, treatment and/or management reported as available for reference by staff at the health facility | 1 | 0 | 1 |  |
|  | ***Average domain score (out of 100) by facility type:*** |  | ***100*** | ***0*** | ***16.7*** | ***0.28*** |
| **C. Diagnostics** | C1. Confirmatory diagnostic testing | Swab or FNA samples collected for confirmatory testing for 100% of patients | 1 | 2 | 0 |  |
|  | C2. Test result reporting process | Test results are received within 7 days and records of results are maintained on-site | 1 | 2 | 0 |  |
|  | ***Average domain score (out of 100) by facility type:*** |  | ***100*** | ***22.2*** | ***0*** | **0.17** |
| **D. Treatment** | D1. Treatment: BU anti-microbials offered | Rifampicin + Clarithromycin 56-day course offered from this facility | 1 | 4 | 2 |  |
|  | D2. Treatment: BU anti-microbials available | Rifampicin + Clarithromycin 56-day course in-stock and viable from this facility | 0 | 0 | 0 |  |
|  | D3. Treatment: BU wound dressing | BU wound dressing, analgesics and antiseptics are available | 1 | 3 | 1 |  |
|  | ***Average domain score (out of 100) by facility type:*** |  | ***66.6*** | ***26.0*** | ***16.7*** | ***0.34*** |
| **E. IPC and physical infrastructure** | E1. Physical infrastructure | Minimum IPC: Hand washing, safe waste disposal, clean gloves, disinfectant, syringe and sharps bin available. | 1 | 6 | 2 |  |
|  | ***Average domain score (out of 100) by facility type:*** |  | ***100*** | ***66.7*** | ***33.3*** | ***0.19*** |
| **F. Patient tracking** | F1. Patient tracking system | New suspected and confirmed cases are recorded at facility. | 1 | 4 | 0 |  |
|  | ***Average domain score (out of 100) by facility type:*** |  | ***100*** | ***44.4*** | ***0*** | ***0.03*** |
| **G. Community management** | G1. Active case finding | Health facility undertakes active case finding for BU | 1 | 6 | 3 |  |
|  | ***Average domain score (out of 100) by facility type:*** |  | ***100*** | ***66.7*** | ***50.0*** | ***0.56*** |
| **H. Staff knowledge** | H1. Staff knowledge: Disease symptoms | Staff member should recognise all clinical forms of BU (nodule, plaque, oedema, osteomyelitis and ulcer) | 1 | 1 | 0 |  |
|  | ***Average domain score (out of 100) by facility type:*** |  | ***100*** | ***11.1*** | ***0*** | **0.45** |
| **BU Readiness Score** | *Calculated as the average of each domain score (out of 100) by facility type* |  | ***95.8*** | ***32.4*** | ***18.1*** | ***0.35*** |

**Table S.2.** Domains and Indicators for leprosy.

| **Domain** | **Indicator** | **Description** | **Hospital (N=1)** | **Health centre (N=9)** | **CHPS (N=6)** | ***P value \**** |
|---|---|---|---|---|---|---|
| **A. Training** | A1. Trained staff: Diagnosis | At least one clinical health facility staff member trained in diagnosis in the last two years | 1 | 1 | 1 |  |
|  | A2. Trained staff: Treatment and Management | At least one clinical health facility staff member trained in treatment and management in the last two years | 1 | 1 | 0 |  |
|  | ***Average domain score (out of 100) by facility type:*** |  | ***100*** | ***11.1*** | ***8.3*** | ***0.84*** |
| **B. Education** | B1. Diagnosis, treatment and management guidelines | At least one guideline covering diagnosis, treatment and/or management reported as available for reference by staff at the health facility | 1 | 1 | 1 |  |
|  | ***Average domain score (out of 100) by facility type:*** |  | ***100*** | ***11.1*** | ***16.7*** | ***0.76*** |
| **C. Diagnostics** | C1. Confirmatory diagnostic testing | Diagnosis of leprosy offered at facility (clinical) | 1 | 2 | 0 |  |
|  | ***Average domain score (out of 100) by facility type:*** |  | ***100*** | ***0.22*** | ***0*** | ***0.23*** |
| **D. Treatment** | D1. Treatment: MDT offered | Leprosy MDT is offered at the facility | 1 | 0 | 0 |  |
|  | D2. Treatment: MDT in stock | Leprosy MDT is in-stock and viable at the facility | 0 | 0 | 0 |  |
|  | ***Average domain score (out of 100) by facility type:*** |  | ***50*** | ***0*** | ***0*** | ***n/a*** |
| **E. IPC and physical infrastructure** | E1. Physical infrastructure | Minimum IPC: Hand washing, safe waste disposal, clean gloves, disinfectant, syringe and sharps bin available. | 1 | 6 | 2 |  |
|  | ***Average domain score (out of 100) by facility type:*** |  | ***100*** | ***66.7*** | ***33.3*** | ***0.19*** |
| **F. Patient tracking** | F1. Patient tracking system | New suspected and confirmed cases are recorded at facility. | 1 | 2 | 1 |  |
|  | ***Average domain score (out of 100) by facility type:*** |  | ***100*** | ***22.2*** | ***16.7*** | ***0.80*** |
| **G. Community management** | G1. Active case finding | Health facility undertakes active case finding for leprosy | 1 | 3 | 0 |  |
|  | G2. Contact tracing | Health facility undertakes contact tracing for leprosy | 1 | 2 | 0 |  |
|  | ***Average domain score (out of 100) by facility type:*** |  | ***100*** | ***16.6*** | ***0*** | ***0.23*** |
| **H. Staff knowledge** | H1. Staff knowledge: Cardinal signs of PB | Staff member should recognise 3 cardinal signs of leprosy | 0 | 1 | 0 |  |
|  | H2. Staff knowledge: Diagnostic signs of MB | Staff member should recognise nodular infiltration, leonine facies and madorosis | 1 | 1 | 0 |  |
|  | H3. Staff knowledge: Disability identification in leprosy | Staff member should recognise sensory loss, anatomical or functional deformities and visual impairment | 1 | 2 | 0 |  |
|  | H4. Staff knowledge: Treatment | Staff member should describe correct treatment regimen and duration for MB and PB leprosy | 1 | 0 | 0 |  |
|  | ***Average domain score (out of 100) by facility type:*** |  | ***75*** | ***11.1*** | **0** | ***0.23*** |
| **Leprosy Readiness Score** | *Calculated as the average of each domain score (out of 100) by facility type* |  | ***90.6*** | ***20.1*** | ***9.4*** | ***0.24*** |

**Table S.3.** Domains and Indicators for yaws.

| **Domain** | **Indicator** | **Description** | **Hospital (N=1)** | **Health centre (N=9)** | **CHPS (N=6)** | ***P value \**** |
|---|---|---|---|---|---|---|
| **A. Training** | A1. Trained staff: Diagnosis | At least one clinical health facility staff member trained in diagnosis in the last two years | 1 | 3 | 0 |  |
|  | A2. Trained staff: Treatment and Management | At least one clinical health facility staff member trained in treatment and management in the last two years | 1 | 3 | 0 |  |
|  | ***Average domain score (out of 100) by facility type:*** |  | ***100*** | ***22.2*** | ***0*** | ***0.23*** |
| **B. Education** | B1. Diagnosis, treatment and management guidelines | At least one guideline covering diagnosis, treatment and/or management reported as available for reference by staff at the health facility | 0 | 0 | 0 |  |
|  | ***Average domain score (out of 100) by facility type:*** |  | ***0*** | ***0*** | ***0*** | ***n/a*** |
| **C. Diagnostics** | C1. Confirmatory diagnostic testing | At least one yaws laboratory diagnostic is offered (rapid diagnostic tests). | 1 | 3 | 0 |  |
|  | ***Average domain score (out of 100) by facility type:*** |  | ***100*** | ***33*** | ***0*** | ***0.13*** |
| **D. Treatment** | D1: Yaws anti-microbials offered | Azithromycin or benzathine penicillin treatment offered | 1 | 5 | 1 |  |
|  | D2: Yaws anti-microbials available | Azithromycin or benzathine penicillin in-stock and viable from this facility | 0 | 3 | 0 |  |
|  | ***Average domain score (out of 100) by facility type:*** |  | ***50*** | ***44.4*** | ***8.3*** | ***0.11*** |
| **E. IPC and physical infrastructure** | E1. Physical infrastructure | Minimum IPC: Hand washing, safe waste disposal, clean gloves, disinfectant, syringe and sharps bin available. | 1 | 6 | 2 |  |
|  | ***Average domain score (out of 100) by facility type:*** |  | ***100*** | ***66.7*** | ***33.3*** | ***0.19*** |
| **F. Patient tracking** | F1. Patient tracking system | New suspected and confirmed cases are recorded at facility. | 1 | 4 | 1 |  |
|  | ***Average domain score (out of 100) by facility type:*** |  | ***100*** | ***44.4*** | ***16.7*** | ***0.38*** |
| **G. Community management** | G1. Active case finding | Health facility undertakes active case finding for yaws | 1 | 5 | 1 |  |
|  | ***Average domain score (out of 100) by facility type:*** |  | ***100*** | ***55.6*** | **0** | ***0.03*** |
| **H. Staff knowledge** | H1. Disease symptoms | Staff member should recognize both major clinical forms of yaws (papilloma and ulcer) | 0 | 2 | 0 |  |
|  | ***Average domain score (out of 100) by facility type:*** |  | ***0*** | ***22.2*** | **0** | ***0.23*** |
| **Yaws Readiness Score** | *Calculated as the average of each domain score (out of 100) by facility type* |  | ***68.8*** | ***36.1*** | ***7.3*** | ***0.05*** |

**Table S.4.** Domains and Indicators for Common Skin Diseases (CSD)

| **Domain** | **Indicator** | **Description** | **Hospital (N=1)** | **Health centre (N=9)** | **CHPS (N=6)** | ***P value \**** |
|---|---|---|---|---|---|---|
| **A. Training** | A1. Trained staff: Diagnosis | At least one clinical health facility staff member trained (or retrained) in diagnosis in the last two years | 1 | 4 | 2 |  |
|  | A2. Trained staff: Treatment and Management | At least one clinical health facility staff member trained (or retrained) in treatment and management in the last two years | 1 | 4 | 2 |  |
|  | ***Average domain score (out of 100) by facility type:*** |  | ***100*** | ***44.4*** | ***33.3*** | ***0.68*** |
| **D. Treatment** | D1. Treatment availability: scabicide | Recommended scabicides are in-stock and viable from this facility during visit | 0 | 0 | 0 |  |
|  | D2. Treatment availability: corticosteroids | Recommended corticosteroids are in-stock and viable from this facility during visit | 0 | 2 | 3 |  |
|  | D3. Treatment availability: antiseptics | Antiseptics are in-stock and viable from this facility during visit | 0 | 2 | 0 |  |
|  | D4. Treatment availability: topical antibiotics | Recommended topical antibiotics are in-stock and viable from this facility during visit | 1 | 2 | 2 |  |
|  | D5. Treatment availability: antifungals | Recommended topical antifungals are in-stock and viable from this facility during visit | 1 | 3 | 1 |  |
|  | D6. Treatment availability: oral antibiotics | Recommended oral antibiotics are in-stock and viable from this facility during visit | 1 | 8 | 4 |  |
|  | D7. Treatment availability: emollient moisturiser | Recommended emollient moisturisers are in-stock and viable from this facility during visit | 1 | 7 | 6 |  |
|  | ***Average domain score (out of 100) by facility type:*** |  | ***57.0*** | **20.6** | **31.0** | ***0.20*** |
| **E. IPC and physical infrastructure** | E1. Physical infrastructure | Minimum IPC: Hand washing, safe waste disposal, clean gloves, disinfectant, syringe and sharps bin available. | 1 | 6 | 2 |  |
|  | ***Average domain score (out of 100) by facility type:*** |  | ***100*** | ***66.7*** | ***33.3*** | ***0.19*** |
| **CSD Readiness score** | *Calculated as the average of each domain score (out of 100) by facility type* |  | **85.7** | **43.9** | **32.9** | **0.40** |

**Table S.5.**
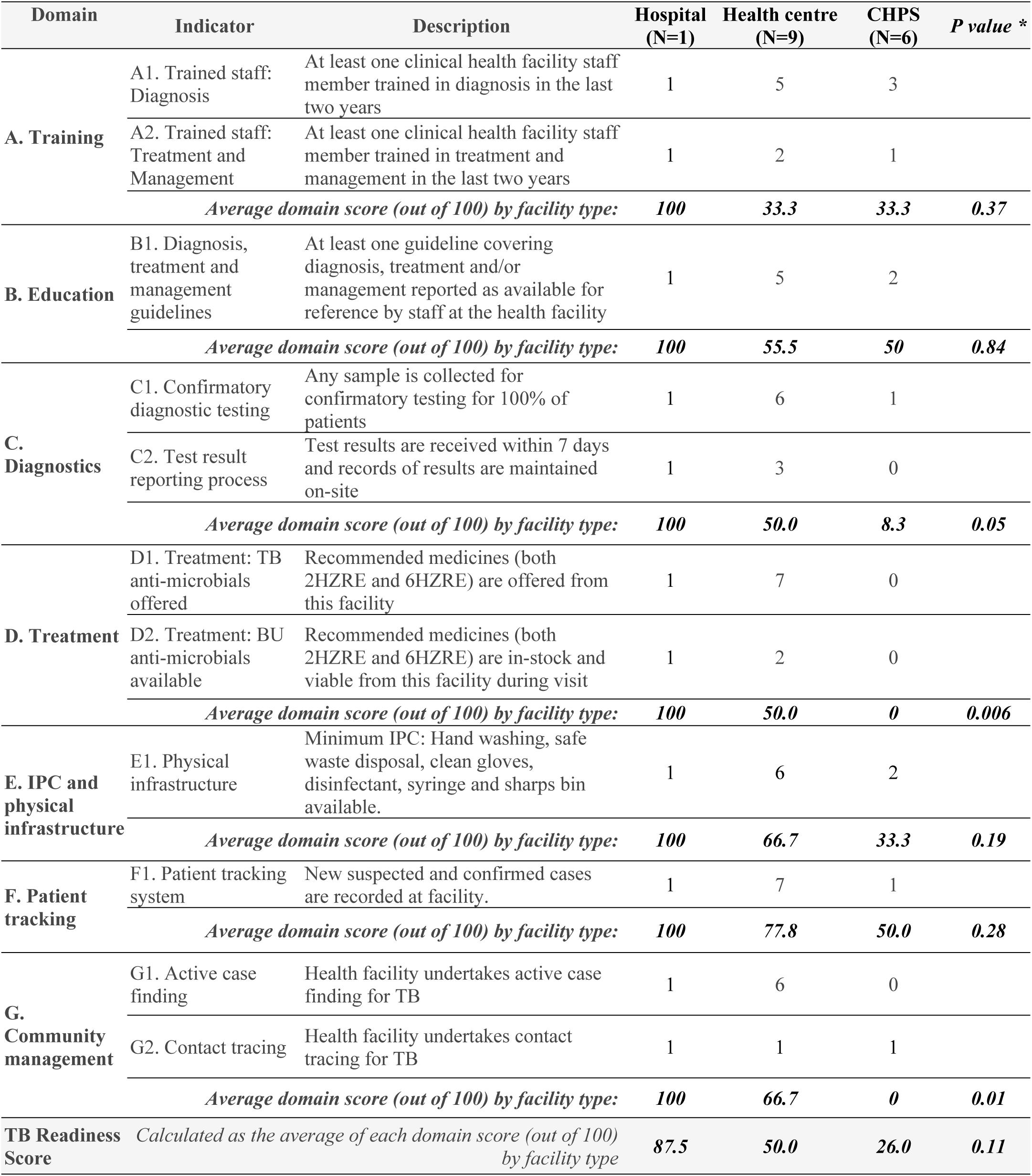
Domains and Indicators for TB.

| **Domain** | **Indicator** | **Description** | **Hospital (N=1)** | **Health centre (N=9)** | **CHPS (N=6)** | ***P value \**** |
|---|---|---|---|---|---|---|
| **A. Training** | A1. Trained staff: Diagnosis | At least one clinical health facility staff member trained in diagnosis in the last two years | 1 | 5 | 3 |  |
|  | A2. Trained staff: Treatment and Management | At least one clinical health facility staff member trained in treatment and management in the last two years | 1 | 2 | 1 |  |
|  | ***Average domain score (out of 100) by facility type:*** |  | ***100*** | ***33.3*** | ***33.3*** | ***0.37*** |
| **B. Education** | B1. Diagnosis, treatment and management guidelines | At least one guideline covering diagnosis, treatment and/or management reported as available for reference by staff at the health facility | 1 | 5 | 2 |  |
|  | ***Average domain score (out of 100) by facility type:*** |  | ***100*** | ***55.5*** | ***50*** | ***0.84*** |
| **C. Diagnostics** | C1. Confirmatory diagnostic testing | Any sample is collected for confirmatory testing for 100% of patients | 1 | 6 | 1 |  |
|  | C2. Test result reporting process | Test results are received within 7 days and records of results are maintained on-site | 1 | 3 | 0 |  |
|  | ***Average domain score (out of 100) by facility type:*** |  | ***100*** | ***50.0*** | ***8.3*** | ***0.05*** |
| **D. Treatment** | D1. Treatment: TB anti-microbials offered | Recommended medicines (both 2HZRE and 6HZRE) are offered from this facility | 1 | 7 | 0 |  |
|  | D2. Treatment: BU anti-microbials available | Recommended medicines (both 2HZRE and 6HZRE) are in-stock and viable from this facility during visit | 1 | 2 | 0 |  |
|  | ***Average domain score (out of 100) by facility type:*** |  | ***100*** | ***50.0*** | ***0*** | ***0.006*** |
| **E. IPC and physical infrastructure** | E1. Physical infrastructure | Minimum IPC: Hand washing, safe waste disposal, clean gloves, disinfectant, syringe and sharps bin available. | 1 | 6 | 2 |  |
|  | ***Average domain score (out of 100) by facility type:*** |  | ***100*** | ***66.7*** | ***33.3*** | ***0.19*** |
| **F. Patient tracking** | F1. Patient tracking system | New suspected and confirmed cases are recorded at facility. | 1 | 7 | 1 |  |
|  | ***Average domain score (out of 100) by facility type:*** |  | ***100*** | ***77.8*** | ***50.0*** | ***0.28*** |
| **G. Community management** | G1. Active case finding | Health facility undertakes active case finding for TB | 1 | 6 | 0 |  |
|  | G2. Contact tracing | Health facility undertakes contact tracing for TB | 1 | 1 | 1 |  |
|  | ***Average domain score (out of 100) by facility type:*** |  | ***100*** | ***66.7*** | ***0*** | ***0.01*** |
| **TB Readiness Score** | *Calculated as the average of each domain score (out of 100) by facility type* |  | ***87.5*** | ***50.0*** | ***26.0*** | ***0.11*** |

## Notes

### Competing Interest Statement

The authors have declared no competing interest.

### Clinical Trial

NA

